# Correlation between Retinal Oximetry and Optical Coherence Tomography in Unilateral Optic Neuritis

**DOI:** 10.64898/2026.11.28.26369037

**Authors:** Dana Trávníková, Tereza Králová, Monika Jasenská, Michal Král, Tomáš Dorňák, Pavel Beneš, Jan Mareš, Martin Šín, Pavel Hok

## Abstract

**Purpose:** To determine whether retinal oxygenation measured in the acute phase of optic neuritis (ON) predicts six-month inner-retinal neuroaxonal loss.

**Methods:** Thirty-four patients with the first unilateral episode of ON, classified as a clinically isolated syndrome, and 60 healthy controls took part in this prospective observational study. Participants underwent dual-wavelength retinal oximetry, optical coherence tomography, and color Doppler imaging (CDI) of the ophthalmic artery, providing measurements of arteriolar saturation, venular saturation and their difference (AVD), retinal nerve fiber layer (RNFL), ganglion cell layer (GCL) and inner plexiform layer (IPL) thickness. Patient visits were scheduled in the acute phase of ON, and at 3- and 6-month follow-up. Spearman’s correlations with Benjamini–Hochberg correction were carried out, with sensitivity analyses considering the number of days since onset, disability, CDI, and excluding optic nerve edema.

**Results:** Follow-up data was available for 26 patients. Higher baseline affected-eye AVD predicted greater baseline-to-6-month pRNFL loss (ρ = −0.733, 95% CI −0.889 to −0.425, *q* = 0.002, n = 24) and lower 6-month IPL (ρ = −0.734), GCL (ρ = −0.691) and pRNFL (ρ = −0.674; all *q* ≤ 0.005) as median affected-eye pRNFL fell from 102.0 to 90.0 µm, GCL from 40.4 to 38.4 µm, and IPL from 34.7 to 32.4 µm. Only exclusion of patients with optic nerve edema (n = 7) attenuated the observed AVD-OCT relationship.

**Conclusion:** Wider acute retinal arterio-venous oxygen difference marked the eyes that lost the most inner-retinal tissue, with intraocular neuritis being proposed as the precipitating factor of accentuated atrophy.

## 1. Introduction

Multiple sclerosis (MS) is a chronic, neurodegenerative disease of the central nervous system (CNS) characterized by demyelination, axonal loss, and progressive neurological disability (Zhang et al. 2025). While standard magnetic resonance imaging (MRI) is essential for diagnosis and monitoring, it primarily quantifies focal lesions but fails to capture the diffuse damage occurring in normal-appearing white and gray matter. Advanced quantitative biomarkers are required to detect these subtle pathological changes (Fleischer et al. 2025).

The afferent visual pathway offers an accessible and non-invasive diagnostic methods, allowing direct monitoring of neuroinflammatory and neurodegenerative processes (Costello & Burton 2018). The optic nerve is the most frequently affected in MS, with pathological evidence of demyelination, irrespective of a clinical history of optic neuritis (ON). The anterior structures of this pathway, particularly the retina, are composed of unmyelinated axons and neuronal cell bodies, making them optically accessible for high-resolution imaging.

Multimodal imaging of the retina has emerged as a powerful approach for this purpose. Optical coherence tomography (OCT) quantifies the irreversible structural loss of retinal axons and neurons, serving as a direct measure of neurodegeneration. In MS, two OCT parameters have been established as sensitive biomarkers of ON, namely retinal nerve fiber layer (RNFL) and ganglion cell or inner plexiform layer (GCL and IPL, respectively; often reported as a single combined measure GCIPL) (Costello & Burton 2018).

In contrast to OCT, retinal oximetry (RO) provides a functional assessment of retinal metabolic activity by measuring oxygen saturation. RO quantifies the tissue’s ability to utilize oxygen and thus provides information about its physiological state (Svrčinová et al. 2020). The main parameters measured are arteriolar saturation (AS), i.e., oxygen saturation in the retinal arterioles, and venular saturation (VS), saturation in the retinal venules. Together, these parameters determine the arteriovenous difference (AVD) – the difference between AS and VS, which directly reflects the amount of oxygen extracted and consumed by the retina, i.e., its demand (Einarsdottir et al. 2018). The difference between RO and OCT is fundamental: OCT measures the amount of remaining nerve tissue, while RO assesses the metabolic function of this tissue. A key question is whether metabolic dysfunction (detected by RO) precedes structural loss (detected by OCT), which has important implications for understanding disease progression (Stefánsson et al. 2017). Svrčinová et al. (2020) observed that patients with unilateral ON showed changes in RO in both the affected and fellow eyes. In acute stage, the AS increased in the affected eyes, possibly reflecting inflammatory processes, while in the chronic phase, AVD decreased bilaterally. In line with this, Einarsdottir et al. (2026) reported lower AVD and higher VS in MS patients with known past ON. Hok et al. (2025) recently reported that RO (specifically VS and AVD) measured early after ON onset was able to significantly predict the persisting visual deficit and extent of RNFL loss (atrophy) after 6 months (Hok et al. 2025). However, small sample size and exploratory nature of their analyses prevented authors from drawing stronger conclusions, thus warranting confirmation in a larger patient cohort. Additionally, there is currently no data on the relationship between RO and GCIPL.

The combination of RO and OCT holds promise for developing more comprehensive prognostic models. For instance, baseline RO measurements may predict future RNFL atrophy and long-term visual impairment, providing critical information for stratifying patients following an episode of acute ON (Hok et al. 2025). Furthermore, as reduced oxygen metabolism in MS is strongly linked to mitochondrial dysfunction, RO could serve as a sensitive biomarker in clinical trials for neuroprotective therapies aimed at improving cellular energy metabolism (Kleerekooper, Petzold & Trip 2020).

Despite this potential, the precise relationship between retinal oximetry and OCT measurements in ON remains incompletely understood, and their combined utility for routine clinical monitoring has not yet been validated. Therefore, this study aimed to investigate the correlation between retinal metabolic function, as measured by RO, and neuro-axonal structural integrity, as measured by OCT, in patients with ON. Using an extended dataset partly overlapping with (Hok et al. 2025), we have primarily hypothesized (H1) that the initial retinal oximetry values at the acute stage of ON would not only correlate with the subsequently decreased RNFL thickness (Hok et al. 2025), but also with the loss of GCL and/or IPL. Further hypotheses were pre-registered at https://osf.io/3d9bf. In brief, we additionally aimed to (H2) assess any potential differences in baseline retinal oxygenation between patients with and without incomplete visual recovery at 6 months after ON onset; (H3) evaluate cross-sectional correlations between OCT and RO parameters at baseline and at the 6-month follow-up; and (H4) search for the same correlations in healthy controls (HCs). Furthermore, to control for potential confounders, (H5) we investigated the influence of degree of disability, time since ON onset, underlying disease duration, age, sex, ophthalmic artery blood flow parameters (Hradílek et al. 2009, Král et al. 2022), and the presence of intraocular neuritis on RO and OCT parameters, as well as (H6) the potential impact of the disease modifying treatment (DMT).

Auxiliary analyses included evaluation of (H7) differences in RO and OCT parameters between patients with ON and healthy controls; (H8) longitudinal changes in RO and OCT parameters across the 6-month follow-up; and (H9) differences between the affected and fellow eyes as a replication of study by Svrčinová et al. (2020).

## 2. Methods

### 2.1. Study design and participants

This is a secondary analysis of retinal imaging data acquired within a prospective observational study conducted 2019-2023 at the Department of Neurology and the Department of Ophthalmology, University Hospital Olomouc, Czechia. Consecutive patients with acute unilateral optic neuritis (ON) were included if meeting the following inclusion criteria: age 18– 65 years, history of acute unilateral ON that occurred during the previous 8 weeks with no systemic steroid treatment prior to current admission, fulfilling the criteria for clinically isolated syndrome (CIS) or relapse-remitting MS as evaluated by a treating neurologist on the basis of the 2017 revised McDonald criteria (Thompson et al. 2018). Furthermore, approximately 2 HCs per patient with no history of neurological or visual symptoms were recruited. The exclusion criteria for both patients and HCs were a history of diabetes; other ocular diseases, including glaucoma, cataracts, and age-related macular degeneration; refractive errors greater than or equal to ± 6 dioptres; and a history of vitrectomy. An additional exclusion criterion for patients was history of recurrent ON in the affected eye.

Patients underwent RO, OCT, and color Doppler imaging (CDI) during three visits, with the first visit scheduled at the start of the study during the acute phase of ON (M0) and the follow-up examinations carried out 3 months (M3) and 6 months (M6) after the M0 visit. All HCs were examined once.

Parts of the dataset (RO and RNFL in up to 24 overlapping patients with ON) were previously published as exploratory analyses in Hok et al. (2025).

The study was carried out in accordance with the World Medical Association Declaration of Helsinki. Written informed consent was obtained from all participants prior to their inclusion in the study, and the study was approved by and conducted in compliance with the Ethics Committee of the University Hospital and Faculty of Medicine and Dentistry of Palacký University Olomouc, approval numbers NV19-06-00216 for the original study and 22/26 for the secondary analysis.

### 2.2. Clinical assessments

The best-corrected visual acuity (BCVA) was measured using an Early Treatment Diabetic Retinopathy Study (ETDRS) visual acuity chart according to the standard protocol (Ferris et al. 1982). Contrast sensitivity was assessed using the PelliTRobson test (Pelli, Robson & Wilkins 1988). A BCVA of < 20/20 and/or a contrast sensitivity score of < 1.65 log units at M6 were considered abnormal outcomes. Patients with MS underwent standard neurological examination, providing disability assessment using the Expanded Disability Status Scale (EDSS) (Kurtzke 1983).

### 2.3. Retinal oximetry

Retinal metabolic function was assessed using a non-invasive Oxymap T1 retinal oximeter (Oxymap ehf., Reykjavik, Iceland) mounted on a Topcon TRC-50DX fundus camera (Topcon Inc., Tokyo, Japan). The device simultaneously captured fundus images at two wavelengths (570 nm and 600 nm) to estimate hemoglobin oxygen saturation based on light absorbance differences. Standardized images were acquired with the optic disc centered and focused on the temporal edge. Oxygen saturation was analyzed in the major retinal arterioles (AS) and venules (VS) within a measurement zone of 1.5 to 3.0 optic disc diameters concentric to the optic nerve head. The AVD was calculated as the difference between AS and VS. Analysis was performed using Oxymap Analyzer software. All images were acquired after sufficient pupil dilation using 1% tropicamide drops.

### 2.4. Optical coherence tomography (OCT)

Structural retinal imaging was performed using a high-resolution Spectralis SD-OCT (Heidelberg Engineering, Heidelberg, Germany) with mydriasis (see above). The peripapillary retinal nerve fiber layer (pRNFL) thickness was measured using a standardized ring scan (12° diameter) centered on the optic nerve head. The GCL and IPL thickness was derived from macular volume scans and calculated as the average of all quadrants of the inner and outer rings of the Early Treatment Diabetic Retinopathy Study (ETDRS) grid excluding the 1-mm circular area centered at the foveola centralis (Krajnc et al. 2025). The Automatic Rescan mode was used for follow-up visits to ensure alignment with baseline scans.

### 2.5. Color Doppler imaging (CDI)

Ophthalmic artery CDI was carried out using 2–8 MHz linear probe (9 L-D, LOGIQ S8, GE Healthcare, Milwaukee, WI, USA), following the protocol of (Modrzejewska 2019) and following parameters were extracted per timepoint as described in (Král et al. 2022): end-diastolic velocity (EDV), peak systolic velocity (PSV), pulsatility index (PI), and resistive index (RI). Only previously unpublished baseline patient data are reported here.

### 2.6. Statistical analysis

Initial statistical analysis was performed using SPSS Statistics 30 (IBM, Armonk, NY, USA, https://www.ibm.com/analytics/spss-statistics-software). The distribution of data for all continuous variables (e.g., pRNFL, GCL and IPL thickness, RO parameters) was determined using the Shapiro-Wilk test. As the distribution of most parameters was non-normal, non-parametric tests were used where appropriate.

Correlations between RO parameters (AS, VS, AVD) and global pRNFL, GCL, IPL thickness, and change in OCT parameters (M6−M0) were assessed using Spearman’s rank correlation coefficient (hypotheses H1, H3, and H4). Differences between subgroups and between patients and healthy controls were assessed using the Wilcoxon rank sum test (hypotheses H2, H7) or Kruskal–Wallis test for more than two groups (H6). Changes over time in the same subjects (e.g. M0 vs. M6) were assessed using the Wilcoxon signed-rank test (hypothesis H8).

Age, sex, time since onset at M0 (TSO), side of lesion, and initial disability (EDSS) were considered as a priori confounders for hypotheses H1-H4. Additionally, CDI parameters, signs of intraocular neuritis (ION) at presentation, and status according to relapsing-remitting MS criteria by M6 were considered in post-hoc sensitivity analyses for H1-H4. The relationship between the confounders and variables of interest were evaluated using Spearman’s rank correlation and Wilcoxon rank sum or signed-rank tests at uncorrected alpha = 0.05 to maximize sensitivity (H5).

Based on the assessment of potential confounders, following sensitivity analyses were performed for any significant unadjusted primary analysis: (1) Analyses with TSO as a covariate; (2) in patients with no clinical sign of ION; and (3) analyses controlling for TSO and ION simultaneously. For (1) and (3), partial rank correlations were performed to accommodate for the covariate. For (2) and (3), statistical tests in the subgroup without ION matched the original analyses. Additionally, the same analyses were performed in the subgroup with ION where appropriate for interpretation.

A multiple comparison correction using Benjamini-Hochberg (1995) false-discovery rate (FDR) algorithm was performed per hypothesis family using custom MATLAB scripts run in MATLAB v. R2023b (MathWorks, Natic, MA, USA). Postprocessing of statistical results, including generation of custom scripts for multiple comparison correction and figure generation was assisted by a generative large language model Claude (Anthropic), used between August and October 2026, all its output was checked against the original SPSS output by the authors.

## 3. Results

### 3.1. Cohort

In total, 35 patients met the inclusion criteria. Out of these, only one had a confirmed history of relapsing-remitting MS at the time of ON onset and was undergoing DMT. We therefore considered this patient to be an outlier, and all subsequent analyses were performed on patients whose condition was classified at onset as clinically isolated syndrome. Of the 34 patients with baseline data (28 women, median age 31.9 years, interquartile range [IQR] 16.1), 3 had recurrent ON in the same eye during the follow-up and 5 withdrew after baseline due to pregnancy or for personal reasons. A total of 26 eligible patients (21 women, median age 30.5 years, IQR 14.8) underwent at the final follow-up OCT examination and constitute the cohort for the longitudinal analysis, with baseline dataset (n = 34) reported where applicable. Sixty healthy individuals constituted the control group (41 women, median age 29.1 years, IQR 6.1; Table 1).

**Table 1.** Demography and clinical characteristics of the cohort.

| **Characteristic** | **Statistic** | **Patients, baseline set** | **Patients, longitudinal set** | **Healthy controls** | **Baseline set vs controls<sup>\*</sup>** | **Longitudinal set vs controls<sup>\*</sup>** |
|---|---|---|---|---|---|---|
| Participants analyzed | n | 34 | 26 | 60 | — | — |
| Age at baseline [y] | median | 31.9 (16.1) | 30.5 (14.8) | 29.1 (6.1) | p = 0.479 | p = 0.700 |
|  | min–max | 19.1–48.1 | 19.1–48.1 | 19.7–47.5 | — | — |
| Females<sup>†</sup> | n (%) | 28 (82.4) | 21 (80.8) | 41 (68.3) | p = 0.155 | p = 0.301 |
| Days from ON onset to M0 | median (IQR) | 11.0 (14.0) | 11.5 (17.0) | — | — | — |
| Days from ON onset to M3 | median (IQR) | — | 103.0 (25.0) | — | — | — |
| Days from ON onset to M6 | median (IQR) | — | 197.5 (34.0) | — | — | — |
| Days from corticosteroid course to M0 | median (IQR) | 2.0 (3.0) | 2.0 (3.0) | — | — | — |
| Interval M0 to M6, days | median (IQR) | — | 186.5 (25.0) | — | — | — |
| EDSS at M0 | median (IQR) | 2.0 (2.0) | 2.0 (2.0) | — | — | — |
| Methylprednisolone dose [mg] | median (IQR) | 5000 (0) | 5000 (0) | — | — | — |
| Signs of ION<sup>†</sup> | n (%) | 11 (32.4) | 7 (26.9) | — | — | — |
| Left-eye ON | n (%) | 19 (55.9) | 14 (53.8) | — | — | — |

**Notes:** <sup>\*)</sup> Group comparisons were performed using the Mann-Whitney U test (age) and Fisher´s exact test (sex), calculated based on the contrast corresponding to this table (34 or 26 patients vs. 60 controls).
**Abbreviations:** EDSS – expanded disability status scale; ION – intraocular neuritis; IQR – interquartile range; M0 – month 0 visit; M3 – month 3 visit; M6 – month 6 visit; ON – optic neuritis.

All 34 included patients were classified as having clinically isolated syndrome at the start of the study; at the M6 follow-up visit, 16 (61.5%) out of the 26 longitudinally followed patients already met the criteria for the relapsing-remitting form of multiple sclerosis. Eleven patients (32.4%) of the baseline sample and seven patients (26.9%) of the longitudinal subset presented with optic nerve edema indicating ION. Routine clinical assessments of anti-oligodendrocyte glycoprotein (anti-MOG) and anti-aquaporin-4 (anti-AQP4) antibodies were performed in 33 and 34 patients, respectively (the missing case was not part of the longitudinal sample). Only one case of positive anti-MOG antibodies was identified (ION positive). The median baseline EDSS score was 2.00 (IQR 2.0 for both datasets) and all patients received high dose methylprednisolone (median cumulative dose 5,000 mg for both datasets). Incomplete recovery of vision at M6 was recorded in 6 of the 26 patients with outcome data (23.1%). There were no differences between the patients and the control group in terms of age (p = 0.479 and p = 0.700; Mann–Whitney U-test for the baseline and longitudinal sample, respectively) or sex (p = 0.155 and p = 0.301; Fisher’s exact test for the baseline and longitudinal sample, respectively). Medians and interquartile ranges for all RO, OCT, and CDI parameters, in both patient sets and in the control group, are provided in Supplementary Tables S1 and S2.

### 3.2. Baseline AVD predicts 6-month inner-retinal atrophy (H1)

Of the 72 correlations in the primary H1 group, 17 reached a p-value < 0.05 and four of these remained significant even after FDR correction, and all four had the same predictor: the baseline AVD value of the affected eye (Fig. 1, see Supplementary Table S3 for complete results). A higher baseline AVD value predicted greater pRNFL loss in the affected eye over the M0TM6 period (ρ = −0.733, 95% confidence interval [CI] −0.889 to −0.425, q = 0.002, n = 24) and a lower affected-eye thickness at M6 for pRNFL (ρ = −0.674, −0.860 to −0.331, q = 0.005, n = 24), GCL (ρ = −0.691, −0.871 to −0.347, q = 0.005, n = 23), and IPL (ρ = −0.734, −0.892 to −0.417, q = 0.002, n = 23). No significant correlations within the unaffected eye were detected and neither absolute AS nor VS on their own survived correction for any of the results.

**Figure 1.**
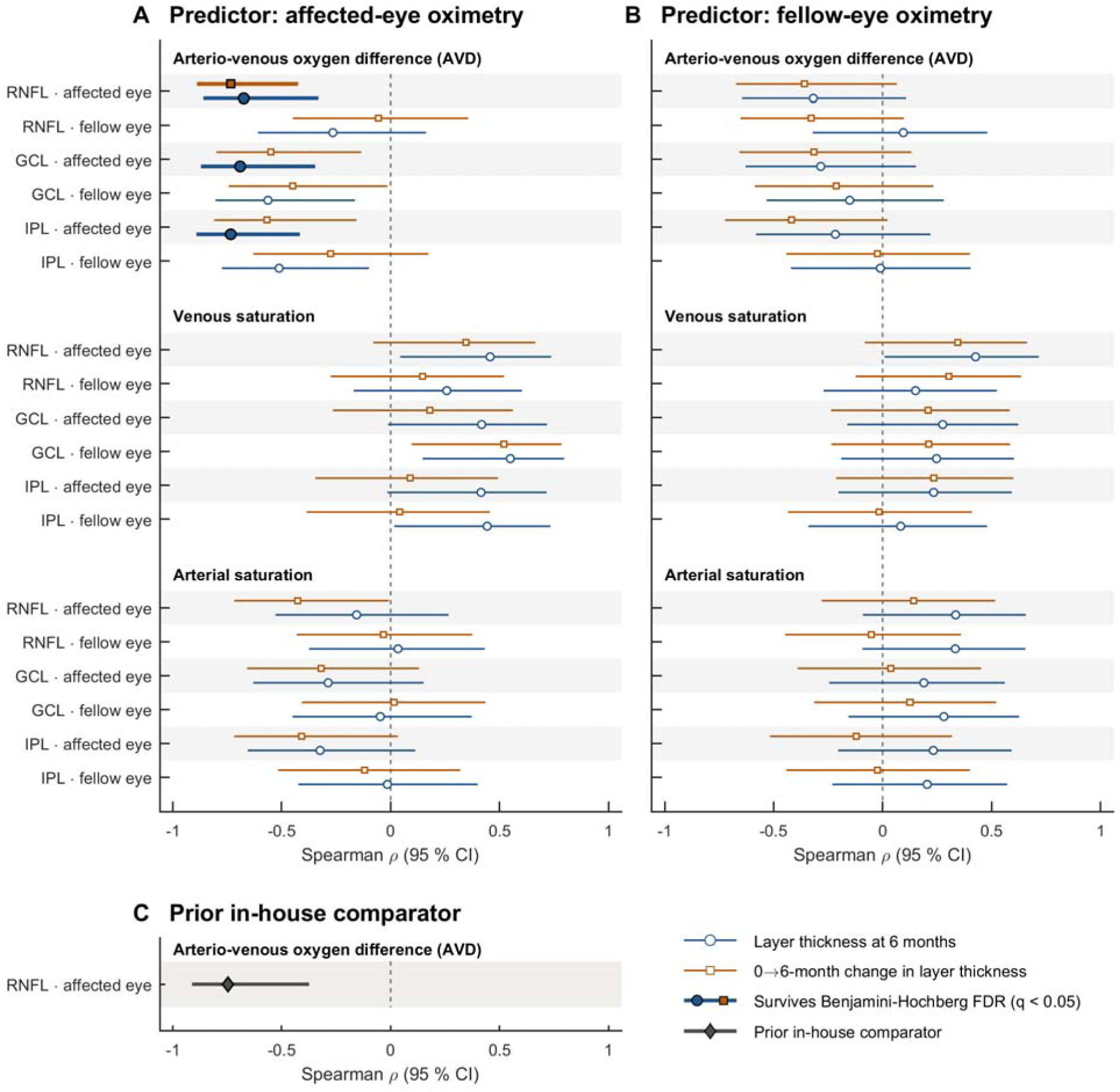
Baseline retinal oximetry and six-month retinal-layer outcomes: all 72 correlations of hypothesis family H1, with a prior-evidence comparator. Spearman rank correlations between baseline (median 11 days after symptom onset) retinal oximetry and six-month OCT outcomes in acute unilateral optic neuritis. **(a)** Predictor measured in the affected eye; **(b)** predictor measured in the fellow eye. Within each panel, tests are grouped by oximetry measure—arterio-venous oxygen difference (AVD), venular saturation, arteriolar saturation—and within each group by retinal layer (peripapillary retinal nerve fiber layer [pRNFL], the ganglion cell layer [GCL], and the inner plexiform layer [IPL]) and outcome eye. Two distinct outcomes are plotted for every layer: layer thickness at six months (open circles, blue) and the 0⍰6-month change in layer thickness (open squares, orange). Marks surviving Benjamini–Hochberg false discovery rate (FDR) correction within the 72-test family (q < 0.05) are drawn filled with a heavy interval bar. **(c)** Shaded band: the prior estimate for baseline affected-eye AVD versus affected-eye RNFL at six months (ρ = −0.747, n = 18) reported by Hok et al. (2025) as a prior in-house result sharing authors and data included in the current study. Vertical dashed line ρ = 0. All intervals are analytic Fisher-z confidence intervals (CI) with the Bonett–Wright standard error.

The association between AVD and retinal thinning was robust across most sensitivity analyses. After adjusting for the number of days since symptom onset to M0 (TSO), CDI (RI or PI), and EDSS using partial rank correlations, the association with the change in pRNFL remained essentially unchanged (lowest effect size: ρ = −0.721, q = 0.005, n = 23−24), with significance also maintained for the M6 pRNFL value (ρ = −0.656, q = 0.012, n = 23−24), GCL (ρ = −0.673, q = 0.012) and IPL (ρ = −0.721, q = 0.005). Of note, including affected-eye PI consistently increased the effect sizes of correlations with pRNFL M0 to M6 change (ρ = −0.738, q = 0.002, n = 23), M6 pRNFL (ρ = −0.688, q = 0.007), GCL (ρ = −0.782, q = 0.001) and IPL (ρ = −0.792, q = 0.001). Consistent point estimates and FDR-corrected significance were observed also when only patients fulfilling the MS criteria at M6 were included (ρ within the range −0.707 to −0.800; q within range 0.011 to 0.017, n = 14–15). After excluding seven patients with ION, the point estimates still retained their direction but were lower in magnitude: ρ = −0.479 (95% CI −0.791 to 0.032, n = 17) for the change in pRNFL from M0 to M6, −0.519 for pRNFL at M6, −0.618 for GCL, and −0.591 for IPL. With n = 16–17, none of these passed the FDR correction (Supplementary Table S4).

### 3.3. Baseline oximetry and visual recovery (H2)

Baseline affected-eye oximetry did not differ between patients with complete and incomplete 6-month visual recovery. The only comparison surviving correction was lower baseline AS in the *fellow* eye of patients with incomplete recovery (Mann–Whitney U, Z = −2.63, *q* = 0.044, n = 24); given the 6-vs-18 group split and the fellow-eye location, we regard this as hypothesis-generating only (Supplementary Table S5).

### 3.4. No concurrent oximetry–OCT correlation (H3, H4)

No oximetry–OCT correlation survived correction in the affected or fellow eye at baseline (M0) or at M6 (H3: 72 tests), nor in healthy controls (H4: 36 tests). For uncorrected results, see Supplementary Table S6 and S7.

### 3.5. Covariates (H5)

Age was not associated with any oximetry or OCT outcome except an isolated correlation with unaffected-eye pRNFL change (ρ = −0.532, p = 0.005, n = 26). Age was therefore not considered as a covariate in any analysis. Similarly, sex was associated with a single weak difference with more pronounced 0–6-month decline in the affected-eye in GCL in males compared to females (p = 0.036, n = 24). Due to the within-subject nature of primary analyses, sex was disregarded as a potential confounder. Side of lesion showed no association with any outcome. In contrast, longer TSO in the baseline cohort (n = 34) correlated negatively with affected-eye arteriolar saturation (ρ = −0.367, p = 0.043, n = 31), unaffected-eye pRNFL (ρ = −0.390, p = 0.022, n = 34), and affected-eye GCL (ρ = −0.454, p = 0.009, n = 32) and IPL (ρ = −0.396, p = 0.025, n = 32) thickness. In the longitudinal cohort (n = 26), baseline TSO still correlated with affected-eye arteriolar saturation (ρ = −0.442, p = 0.031, n = 24) and additionally correlated positively with affected-eye GCL change (ρ = 0.411, p = 0.046, n = 24), whereas remaining correlations were no longer significant (unaffected-eye pRNFL: ρ = −0.334, p = 0.096, n = 26; affected-eye GCL: ρ = −0.294, p = 0.164, n = 24; IPL: ρ = −0.240, p = 0.258, n = 24, respectively). We therefore treated TSO as a covariate affecting both arteriolar saturation and OCT; however, adjusting for it did not weaken the principal H1 correlations (see Section 3.2).

For baseline EDSS, no cross-sectional correlations with concurrent OCT or RO parameters were detected. In the longitudinal sample, however, baseline EDSS was correlated with follow-up OCT outcomes with consistent effect sizes, though only two correlations were significant at the uncorrected level: affected-eye IPL thickness at M3 (ρ = −0.426, p = 0.034, n = 25) and pRNFL M6−M0 change (ρ = −0.395, p = 0.046, n = 26). Correlations between EDSS at M3 or M6 and concurrent OCT and RO parameters were weak and less consistent, with M6 EDSS correlated only with M6 affected-eye AS (ρ = −0.479, p = 0.013, n = 26). Because all patients with prior relapsing-remitting MS were excluded, initial EDSS in this cohort was driven almost entirely by acute-onset visual deficit (Spearman correlation between baseline EDSS and BCVA was −0.704 and −0.695, for the baseline and longitudinal dataset, respectively). Adjusting for EDSS therefore controls for symptom severity associated with the clinical signal of interest (greater baseline deficit being possibly associated with more severe inflammation and subsequently with greater subsequent GCL/RNFL loss, see (Lee et al. 2017)) rather than for a unrelated confounding factor.

Baseline CDI parameters were included to screen for concurrent blood vessel disease and as potential confounders of the baseline RO (Král et al. 2022, Hradílek et al., 2009). First, CDI did not identify any cases of ophthalmic artery pathology and there were no inter-eye differences in CDI parameters at uncorrected p < 0.05 (Wilcoxon signed rank text). Furthermore, correlations with RO and OCT parameters of the same eye were investigated. At baseline, the only significant correlation was observed between the affected-eye AVD and RI (ρ = −0.409, p = 0.031, n = 28). In the longitudinal patient subset, this was no longer significant at M0 (ρ = −0.352, p = 0.099, n = 23). For OCT, neither baseline nor longitudinal dataset revealed significant correlations with CDI at uncorrected p < 0.05.

Intraocular neuritis (ION; clinically evident disc edema) was the covariate with the broadest influence. In the full baseline sample (n = 34), affected-eye pRNFL differed significantly by ION status (Mann–Whitney, p = 0.031), consistent with acute edema elevating apparent fiber-layer thickness. In the longitudinal subsample (n = 26), pRNFL was no longer significantly elevated. The ION presence was instead associated with increased affected-eye AVD at baseline (p = 0.024); with lower affected- and unaffected-eye pRNFL at M3 (p = 0.006 and 0.048) and M6 (p = 0.022 and 0.055); with lower affected-eye GCL at M3 (p = 0.047) and affected-eye IPL at M6 (p = 0.029). This was reflected by a larger 0–6-month decline in affected-eye pRNFL (p = 0.007) and in affected- and unaffected-eye IPL (p = 0.047 and 0.006). Given this pattern— broadly consistent with acute peripapillary edema in the ION subgroup inflating early pRNFL and being followed by disproportionate thinning of pRNFL, IPL, and to a less extent, GCL—ION was considered as an exclusion criterion in sensitivity analyses.

Patients with and without ION were additionally compared from the perspective of CDI parameters. Non-parametric Mann-Whiteney tests revealed lower affected-eye PI and unaffected-eye RI in ION-positive subjects at uncorrected level (p = 0.035 and 0.041, respectively). Differences in affected-eye RI did not reach uncorrected significance (p = 0.057). No significant differences were observed in the longitudinal dataset (lowest p = 0.092 for unaffected-eye RI). Despite the borderline significance, affected-eye PI and RI were considered as additional covariates for the H1 sensitivity analysis based on previous evidence (Hradílek et al. 2009).

Finally, comparisons of RO, OCT, and CDI parameters between patients meeting the 2017 relapsing-remitting MS criteria (Thompson et al. 2018) by M6 (n = 16) and the remaining patients detected no significant differences at uncorrected p < 0.05. Still, a sensitivity analysis in the subset of patients fulfilling the MS criteria was performed to assess possible influence of alternative diagnoses.

### 3.6. Disease-modifying therapy (H6)

Overall, neither RO nor OCT parameters differed significantly across DMT groups (categorized as none, moderate-efficacy, or high-efficacy; Kruskal–Wallis, n = 24–26 with complete DMT data) for any of the 42 baseline, M3, or M6 outcomes. The one exception (at uncorrected alpha = 0.05) was the 0–6-month decline in affected-eye GCL thickness, which differed across groups (H(2) = 6.48, p = 0.039). However, no pairwise comparisons survived correction for multiple comparisons.

### 3.7. Auxiliary analyses

#### 3.7.1. Patients versus controls (H7)

No oximetry variable differed between patients and controls at any visit (best uncorrected *p* = 0.056). In contrast, the structural differences were robust (Figure 2, Supplementary Table S8): affected-eye GCL and IPL were already lower than controls at baseline (GCL: Z = −3.59, *q* = 0.002; IPL: Z = −2.90, *q* = 0.016; n_1/2_ = 32/60) and remained lower at M3 and M6 (GCL M6: Z = −5.74, *q* < 0.001; IPL M6: Z = −5.08, *q* < 0.001; n_1/2_ = 25/60); fellow-eye GCL and IPL were also below control values at baseline (*q* = 0.032 and 0.025, respectively) and remained lower throughout the follow-up (*q* = 0.016–0.023). Affected-eye pRNFL did not differ from controls at baseline (uncorrected p = 0.234) but was lower by M3 (Z = −2.89, *q* = 0.016, n_1/2_ = 26/60) and M6 (Z = −3.86, *q* = 0.001, n_1/2_ = 26/60)..

**Figure 2.**
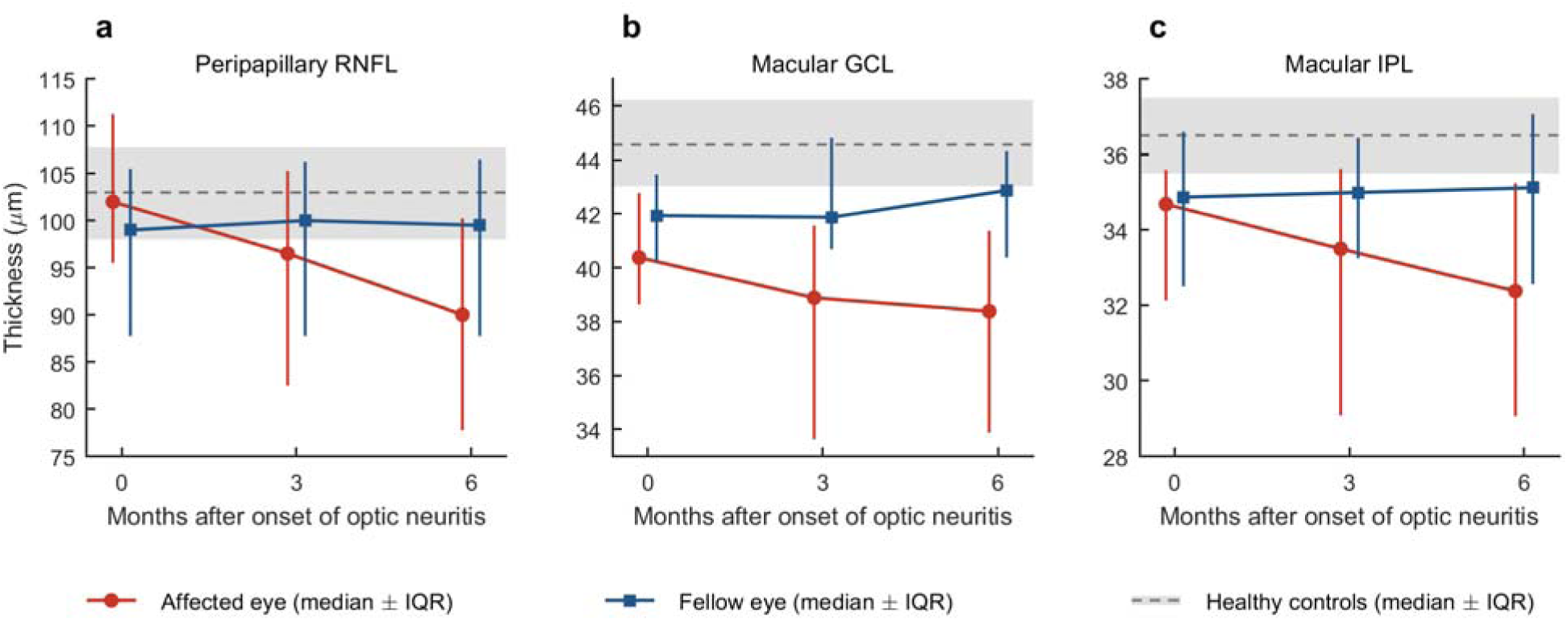
Peripapillary retinal nerve fiber layer (pRNFL) and inner-retinal layer thickness over six months after acute unilateral optic neuritis. pRNFL (**panel a**), macular ganglion cell layer (GCL; **panel b**) and macular inner plexiform layer (IPL; **panel c**) in the affected eye (red circles) and the fellow eye (blue squares) at baseline and months 3 and 6. Points are the medians; the bars indicate the 25^th^ and 75^th^ quartile. Per-timepoint n was 24– 26 (Supplementary Table S9). The gray band spans the random-eye interquartile range (IQR) of the healthy control group and the dashed line the median (n = 60). Affected-eye thickness differed from baseline at both month 3 and month 6 in all three layers (Wilcoxon signed-rank test, q ≤ 0.021, Benjamini–Hochberg correction within the 36-test hypothesis family). In the fellow eye only the GCL change at month 3 survived correction (q = 0.021, n = 24); the per-visit median remained unchanged 41.9, so this within-subject shift is not visible as a change in the per-visit distribution.

#### 3.7.2. Change over follow-up (H8)

Within patients, no significant changes in oximetry values were detected (Supplementary Table S9). For longitudinal-sample OCT, affected-eye pRNFL fell from a median 102.0 µm at baseline to 90.0 µm at M6 (Wilcoxon Z = −3.60, *q* = 0.012, n = 26), with significant thinning in both the M0TM3 and M3TM6 intervals (*q* = 0.016 and *q* = 0.018, respectively). Affected-eye GCL fell from 40.4 at M0 to 38.4 µm at M6 and IPL from 34.7 to 32.4 µm (both *q* = 0.016, n = 24), with significant change M0TM3 for both GCL (q = 0.016) and IPL (q = 0.021), but not for M3TM6, see Fig. 2 and Supplementary Table S9. In the fellow eye, the only comparison surviving correction was a small early increase in GCL (median difference M0TM3 +0.56 µm, range −0.63 to 1.88, IQR = 1.06, q = 0.021); the corresponding medians equaled to 41.9 µm, so the within-subject shift did not affect the overall distribution of GCL values.

#### 3.7.3. Affected versus fellow eye (H9)

At baseline, affected-eye pRNFL exceeded fellow-eye pRNFL, across the full sample (*q* = 0.001, n = 34), while fellow-eye GCL exceeded affected-eye GCL (*q* = 0.028, n = 32), but no difference was observed for IPL. No between-eye differences in RO were observed in the complete sample.

In the longitudinal cohort (n = 26), the acute affected-eye excess in pRNFL was reversed over follow-up, matching the differences in GCL and IPL: by M3, affected-eye pRNFL, GCL and IPL were all lower than the fellow-eye values (pRNFL: q = 0.024, n = 26; GCL: q < 0.001, n = 25; IPL: q = 0.002, n = 25), which remained significant at M6 (pRNFL: q = 0.002, n = 26; GCL: q < 0.001, n = 25; IPL: q < 0.001, n = 25) within the overall 21-test hypothesis family. The M0–>M6 decline was correspondingly larger in the affected eye for pRNFL, GCL, and IPL (pRNFL: q < 0.001, n = 26; GCL: q < 0.001, n = 24, and IPL: q = 0.001, n = 24). Among RO parameters, AVD was higher and VS was lower in the affected eyes at M6 (VS: q = 0.014, n = 26; AVD: q = 0.032, n = 26).

## 4. Discussion

In acute unilateral optic neuritis, the AVD measured in the affected eye within roughly two weeks of onset predicted the magnitude of six-month inner-retinal atrophy across all three layers examined—pRNFL, GCL and IPL—with large effect sizes (ρ ≈ −0.67 to −0.73). Absolute AS and VS did not survive correction for any outcome, indicating that the prognostic information lies in the extraction gradient rather than in either saturation alone. At the same time, oximetry carried no cross-sectional signal: it did not separate patients from controls at any visit and did not correlate with concurrent thickness in patients or controls. Together these findings position acute retinal oxygen extraction as a potential prognostic, not a diagnostic, marker of tissue at risk.

### 4.1. Interpretation

The apparent discrepancy between the robust RO-OCT predictions and the absence of any consistent cross-sectional correlations, group differences, or longitudinal changes in RO poses a significant interpretational challenge. One of the possible explanations is a hidden factor affecting the baseline RO measurement and, at the same time, the OCT outcomes. Several findings point towards ION as a potential candidate as the common cause. First, patients with ION had greater affected-eye atrophy in pRNFL, IPL, and to a less extent, in GCL; second, baseline affected-eye AVD was modestly increased in those with ION; third, exclusion ION lowered the effect sizes of the observed AVD-OCT correlations.

Taken together, our findings suggest ION may act as a hidden factor that partly explains the H1 correlation between AVD and OCT outcomes. We therefore propose that ION could raise baseline AVD and predict larger subsequent atrophy. The persistence of borderline AVD–outcome correlation after adjusting for clinically confirmed ION would suggest in this context either another contributing mechanism or implicate that oximetry may also reflect sub-clinical intraocular inflammation or edema, which would make clinically assessed ION an under-ascertained confound throughout these analyses.

A wider acute AVD implies greater oxygen extraction per unit of blood flow. One reading is that inflamed, energetically stressed tissue extracts more oxygen (Svrčinová et al. 2020) and that the intensity of this acute metabolic stress indexes the volume of tissue that will subsequently be lost. An alternative reading is hemodynamic: reduced perfusion with preserved demand widens the AVD (Stefánsson et al. 2017), a scenario previously rejected by Svrčinová et al. (2020) on the basis of normal blood flow values and vessel diameters in Doppler ultrasonography. Here, CDI revealed no consistent abnormalities or associations with RO across the entire patient dataset except for an isolated negative correlation between affected-eye AVD and RI, a parameter of downstream vascular territory resistance, which matches an association previously reported in healthy subjects (Král et al. 2022). Patients with ION showed tendency for lower PI and RI, yet their inclusion in the sensitivity analyses did not eliminate but rather strengthened the main finding of AVD-OCT correlation. Global ophthalmic hemodynamic changes are therefore an unlikely cause of this relationship. More circumscribed hampered blood flow through the capillary circulation with resulting prolonged oxygen extraction poses, nevertheless, a plausible explanation of locally increased AVD in case of papillar edema, as recently reported by Březík et al. (2025).Regardless of the causal mechanism, association between intraocular edema and the subsequent retinal tissue loss contradicts some previous OCT studies that found no conclusive link between ION and subsequent thinning (Henderson et al. 2010, Lee et al. 2017). More severe thinning and ION are both frequently associated with myelin oligodendrocyte glycoprotein antibody-associated disease (MOGAD) (Chen et al. 2022, Pakeerathan et al. 2022). Here, anti-MOG antibodies were found negative, except one case coinciding with ION, whose affected-eye AVD at M0 was 39 % (i.e., above the median) and showed marked thinning in pRNFL, GCL and IPL (45 µm, 21.4 µm, and 10.6 µm, respectively). Even though only a single anti-MOG antibody positive case was affirmed, only 16 out of the 26 longitudinally assessed patients (3 out of 11 with ION) fulfilled the MS criteria within the 6-month follow-up. An additional sensitivity analysis in these patients still reproduced all the results of the primary H1 analysis, effectively ruling out an alternative diagnosis as a hidden factor. For this reason, we speculate that the true association between ION and atrophy may have been missed in previous studies due to underestimated incidence of ION, possibly being masked by pre-existing atrophy as observed in the fellow eyes in patients with their first episode of ON.

### 4.2. The fellow eye is engaged, not a clean control

Despite the fact that only patients with first ever episode of unilateral ON were included, fellow-eye GCL and IPL were already below control values at baseline. Subclinical involvement of the fellow eye after unilateral ON—whether via prior subclinical pathology, trans-synaptic effects, or systemic processes—is consistent with the chronic bilateral OCT changes described previously (Leinonen et al. 2026). An intriguing finding was a small early GCL *increase* at M3 (median difference 0.56 µm), the only within-patient fellow-eye change surviving correction. Though within segmentation variability, it was mirrored by a similar pattern in the no-edema subgroup. This unexpected finding of early increase in GCL in the fellow eye has—to our knowledge—not been published before. Despite its consistency, the very small effect size prevents us from drawing stronger conclusions. Transient effect of the systemic corticosteroid treatment should be considered in future studies as a potential underlying mechanism.

### 4.3. Replication and context

The lead finding matches a preliminary report from the same research group: Hok et al. (2025) reported baseline AVD predicting six-month pRNFL at ρ = −0.747 (n = 18) as an exploratory finding in a study focusing on structural magnetic resonance imaging predictors of ON outcomes. The present estimate for the same correlation in an extended patient sample is −0.673 (six-month level) and −0.729 (six-month change). Because of the overlapping cohort, this result should be regarded as an in-house confirmation rather than an independent external replication. The novel contribution lies in the layer-resolved association with macular layer thickness; to our knowledge, no previous study has related acute oximetry to separately segmented GCL and IPL measurements.

The present study also extends previous results of the same study group in an independent patient sample: Svrčinová et al. (2020, 2018) described elevated affected-eye AS acutely and a bilateral AVD decrease 6 months after ON. While none of those results were replicated in the current study, a more specific reconciliation with Svrčinová et al. (2020) is possible via ION-positive cases, in whom we observed increased baseline affected-eye AVD. We therefore speculate that the previously reported inter-eye differences and longitudinal changes (Svrčinová et al. 2020) may have been driven by a fraction of patients with ION, which was not evaluated in (Svrčinová et al. 2020).

Svrčinová et al. (2020) also reported a negative correlation between pRNFL and both AS and VS at 6 months. At uncorrected alpha, we found a similar negative AS–RNFL correlation, but not for VS. Another discrepancy pertains a small independent cohort by Einarsdottir et al. (2018) and their follow-up study (Einarsdottir et al. 2026), in which they reported lower AVD and increased VS in patients with MS and history of ON, i.e., an opposite of our within-subject observations of inter-eye differences at 6-month follow-up (H9). In general, these divergent results may arise from differences among the inclusion criteria: whereas in our study, all patients were included within 8 weeks after ON onset, Svrčinová et al. (2020, 2018) included patients within 3 months after onset, and Einarsdottir et al. (2026, 2018) included patients with past ON (> 6 months prior to inclusion in (Einarsdottir et al. 2026), median 2 years in (Einarsdottir et al. 2018)), effectively allowing more time for chronic retinal changes to develop and potentially to reverse any early findings. Nevertheless, inconsistent results should be interpreted with caution and require further confirmation.

### 4.4. Limitations

First, the sample is small (26 longitudinal patients; per-test *n* 22–24), and the high-efficacy DMT arm (n = 4) renders the treatment comparison untestable. Second, confidence intervals are analytic (Fisher *z* with a rank-correlation standard error) rather than bootstrapped. Third, corticosteroid timing was nearly uniform (median 2 days before baseline imaging), so steroid effects on acute oximetry cannot be separated from the episode itself. Finally, the cohort was predominantly female (82 %); limiting generalization to men as it rests on few observations.

## 5. Conclusion

A five-minute, non-invasive retinal oximetry fundus measurement at presentation identified the eyes that went on to lose the most inner-retinal tissue over six months. We propose a possible mechanism that relies on detecting disc edema in ON, which may be underdiagnosed in ON associated with MS due to being masked by pre-existing pRNFL atrophy, present even in the fellow eyes with no history of ON during the first ever ON. Acute retinal oxygen extraction deserves further evaluation as a stratification variable for neuroprotection trials after acute ON, where enrolling the eyes at highest structural risk is precisely the design problem.

## Acknowledgements

Authors thank Dr. Martina Sapieta, Dr. Anna Arkhipova, Dr. Kruznev Nijhar Singh, Dr. Dalibor Zimek, and Mr. Ondřej Římánek for their support during recruitment, data acquisition and data extraction. Authors also thank Prof. Jan Kremláček for his support during data interpretation.

## Generative AI use declaration

During manuscript preparation, the authors used Claude (Anthropic) to assist with generating MATLAB scripts for multiple comparison correction and figure generation, integrating statistical results into the text, and with language editing. The AI-generated text was reviewed, verified against the underlying data, and edited by the authors, who take full responsibility for the accuracy and content of the published work.

## Data availability statement

All data produced in the present study are available upon reasonable request to the authors.

