## Supplementary Material for "Correlation between Retinal Oximetry and Optical Coherence Tomography in Unilateral Optic Neuritis"

E-mail address: pavel.hok@ceitec.muni.cz
Postal address: Behavioural and Social Neuroscience,
CEITEC – Central European Institute of Technology,
Masaryk University,
Kamenice 753/5
625 00 Brno, Czechia
Phone: +420 549 496 304

**Supplementary Table S1.** Descriptive statistics for the retinal oximetry (RO) and optical coherence tomography (OCT) parameters: median and interquartile range (IQR) with the per-variable valid n (RNFL and macular OCT n are provided separately). The patient baseline set includes 34 patients with baseline data, the longitudinal consists of 26 patients with the last follow-up examination.

| Group | Eye | Visit | AS [%] | VS [%] | AVD [%] | RO n | pRNFL [µm] | GCL [µm] | IPL [µm] | OCT n |
|---|---|---|---|---|---|---|---|---|---|---|
| **Patients baseline** | AE | M0 | 98.0 ±4.0 | 66.0 ±6.0 | 31.0 ±8.0 | 31 | 104.0 ±19.5 | 41.3 ±5.8 | 34.9 ±3.8 | 34 / 32 |
| | FE | M0 | 97.0 ±3.0 | 67.0 ±9.0 | 30.0 ±6.0 | 31 | 101.0 ±17.3 | 42.8 ±3.6 | 35.6 ±3.2 | 34 / 32 |
| **Patients longitudinal** | AE | M0 | 97.0 ±3.8 | 66.0 ±4.8 | 31.0 ±7.8 | 24 | 102.0 ±15.8 | 40.4 ±4.2 | 34.7 ±3.5 | 26 / 24 |
| | | M3 | 97.5 ±3.0 | 65.0 ±8.5 | 32.5 ±8.8 | 24 | 96.5 ±22.8 | 38.9 ±7.9 | 33.5 ±6.5 | 26 / 25 |
| | | M6 | 98.0 ±5.3 | 67.0 ±9.5 | 32.5 ±7.3 | 26 | 90.0 ±22.5 | 38.4 ±7.5 | 32.4 ±6.2 | 26 / 25 |
| | FE | M0 | 97.0 ±4.8 | 66.5 ±8.8 | 29.0 ±6.8 | 24 | 99.0 ±17.8 | 41.9 ±3.3 | 34.9 ±4.1 | 26 / 24 |
| | | M3 | 97.0 ±7.3 | 65.5 ±9.5 | 32.0 ±6.8 | 24 | 100.0 ±18.5 | 41.9 ±4.1 | 35.0 ±3.2 | 26 / 25 |
| | | M6 | 97.0 ±3.3 | 68.0 ±7.0 | 29.5 ±6.3 | 26 | 99.5 ±18.8 | 42.9 ±3.9 | 35.1 ±4.5 | 26 / 25 |
| **HCs** | AE* | M0 | 97.0 ±3.0 | 65.0 ±7.0 | 32.0 ±6.0 | 59 | 103.0 ±9.8 | 44.6 ±3.2 | 36.5 ±2.0 | 60 / 60 |
| | FE* | M0 | 97.0 ±4.0 | 66.0 ±6.0 | 31.0 ±7.0 | 59 | 102.5 ±8.0 | 44.5 ±3.3 | 36.4 ±2.2 | 60 / 60 |

**Notes:** *) Randomly selected eye.

**Abbreviations:** AE – affected eye; AS – arteriolar oxygen saturation; AVD – arteriovenous difference in oxygen saturation; FE – fellow eye; GCL – ganglion cell layer; HCs – healthy controls; IPL – inner plexiform layer; IQR – interquartile range; M0 – Month 0 (baseline) visit; M3 – Month 3 visit; M6 – Month 6 visit; OCT – optical coherence tomography; pRNFL – peripapillary retinal nerve fiber layer; RO – retinal oximetry; VS – venular oxygen saturation.

**Supplementary Table S2.** Descriptive statistics for the color Doppler imaging (CDI) parameters: median and interquartile range (IQR) with the per-variable valid n. The patient baseline set includes 34 patients with baseline data, the longitudinal set 26 patients.

| Group | Eye | Visit | PSV | EDV | PI | RI | CDI n |
|---|---|---|---|---|---|---|---|
| **Patients baseline** | AE | M0 | 67.5 ±27.9 | 15.6 ±8.40 | 1.68 ±0.49 | 0.78 ±0.08 | 31 |
| | FE | M0 | 64.2 ±33.8 | 13.8 ±9.60 | 1.72 ±0.43 | 0.75 ±0.07 | 31 |
| **Patients longitudinal** | AE | M0 | 67.5 ±30.9 | 16.2 ±8.85 | 1.65 ±0.49 | 0.78 ±0.09 | 25 |
| | | M3 | 59.9 ±30.9 | 16.0 ±6.58 | 1.39 ±0.51 | 0.72 ±0.10 | 22 |
| | | M6 | 58.4 ±25.4 | 16.3 ±7.1 | 1.38 ±0.46 | 0.72 ±0.09 | 23 |
| | FE | M0 | 66.8 ±34.8 | 15.1 ±9.4 | 1.63 ±0.48 | 0.75 ±0.09 | 25 |
| | | M3 | 59.5 ±28.0 | 14.8 ±6.9 | 1.48 ±0.69 | 0.74 ±0.12 | 22 |
| | | M6 | 61.3 ±25.1 | 16.7 ±7.8 | 1.40 ±0.29 | 0.71±0.08 | 23 |

**Abbreviations:** AE – affected eye; AS – arteriolar oxygen saturation; CDI – color Doppler imaging; EDV – end-diastolic velocity; FE – fellow eye; IQR – interquartile range; M0 – Month 0 (baseline) visit; M3 – Month 3 visit; M6 – Month 6 visit; PI - pulsatility index; PSV - peak systolic velocity; RI - resistive index.

**Supplementary Table S3.** Spearman rank correlations between baseline (M0, median 11.5 days after symptom onset) retinal oximetry and six-month optical coherence tomography (OCT) outcomes, showing all 72 tests of the primary H1 family. The 95% confidence intervals are analytic Fisher-z intervals with the Bonett–Wright standard error for rank correlations, computed from each test’s own ρ and n. Benjamini–Hochberg false discovery rate-corrected (FDR) q values are corrected within the 72-test primary family.

| | Outcome | | | | | | | | |
|---|---|---|---|---|---|---|---|---|---|
| **Predictor (M0)** | **layer** | **eye** | **timepoint** | **n** | **ρ** | **95% CI** | **p (uncorr.)** | **q (BH)** | |
| AVD – AE | pRNFL | AE | M6 | 24 | **-0.674** | -0.860 to -0.331 | 0.000 | **0.005** | **†** |
| | | | M6−M0 | 24 | **-0.733** | -0.889 to -0.425 | 0.000 | **0.002** | **†** |
| | | FE | M6 | 24 | -0.265 | -0.609 to 0.162 | 0.210 | 0.425 | |
| | | | M6−M0 | 24 | -0.056 | -0.450 to 0.356 | 0.795 | 0.954 | |
| | GCL | AE | M6 | 23 | **-0.691** | -0.871 to -0.347 | 0.000 | **0.005** | **†** |
| | | | M6−M0 | 22 | -0.550 | -0.801 to -0.135 | 0.008 | 0.072 | |
| | | FE | M6 | 23 | -0.563 | -0.804 to -0.164 | 0.005 | 0.068 | |
| | | | M6−M0 | 22 | -0.451 | -0.743 to -0.014 | 0.035 | 0.181 | |
| | IPL | AE | M6 | 23 | **-0.734** | -0.892 to -0.417 | 0.000 | **0.002** | **†** |
| | | | M6−M0 | 22 | -0.567 | -0.810 to -0.157 | 0.006 | 0.068 | |
| | | FE | M6 | 23 | -0.512 | -0.774 to -0.099 | 0.013 | 0.094 | |
| | | | M6−M0 | 22 | -0.277 | -0.631 to 0.172 | 0.212 | 0.425 | |
| AVD – FE | pRNFL | AE | M6 | 24 | -0.318 | -0.646 to 0.108 | 0.130 | 0.350 | |
| | | | M6−M0 | 24 | -0.359 | -0.673 to 0.066 | 0.085 | 0.307 | |
| | | FE | M6 | 24 | 0.095 | -0.321 to 0.481 | 0.657 | 0.830 | |
| | | | M6−M0 | 24 | -0.328 | -0.652 to 0.098 | 0.118 | 0.340 | |
| | GCL | AE | M6 | 23 | -0.284 | -0.629 to 0.154 | 0.189 | 0.423 | |
| | | | M6−M0 | 22 | -0.316 | -0.657 to 0.133 | 0.152 | 0.364 | |
| | | FE | M6 | 23 | -0.151 | -0.532 to 0.281 | 0.491 | 0.685 | |
| | | | M6−M0 | 22 | -0.214 | -0.586 to 0.233 | 0.339 | 0.546 | |
| | IPL | AE | M6 | 23 | -0.217 | -0.581 to 0.219 | 0.320 | 0.546 | |
| | | | M6−M0 | 22 | -0.418 | -0.723 to 0.023 | 0.053 | 0.210 | |
| | | FE | M6 | 23 | -0.010 | -0.421 to 0.404 | 0.963 | 0.963 | |
| | | | M6−M0 | 22 | -0.025 | -0.442 to 0.401 | 0.913 | 0.959 | |
| VS – AE | pRNFL | AE | M6 | 24 | 0.457 | 0.044 to 0.736 | 0.025 | 0.163 | |
| | | | M6−M0 | 24 | 0.345 | -0.080 to 0.664 | 0.098 | 0.327 | |
| | | FE | M6 | 24 | 0.257 | -0.170 to 0.603 | 0.225 | 0.438 | |
| | | | M6−M0 | 24 | 0.146 | -0.275 to 0.521 | 0.495 | 0.685 | |
| | GCL | AE | M6 | 23 | 0.418 | -0.012 to 0.717 | 0.047 | 0.208 | |
| | | | M6−M0 | 22 | 0.179 | -0.265 to 0.561 | 0.425 | 0.637 | |
| | | FE | M6 | 23 | 0.550 | 0.147 to 0.796 | 0.007 | 0.068 | |
| | | | M6−M0 | 22 | 0.520 | 0.097 to 0.784 | 0.013 | 0.094 | |
| | IPL | AE | M6 | 23 | 0.415 | -0.015 to 0.715 | 0.049 | 0.208 | |
| | | | M6−M0 | 22 | 0.089 | -0.346 to 0.493 | 0.694 | 0.861 | |
| | | FE | M6 | 23 | 0.443 | 0.017 to 0.733 | 0.034 | 0.181 | |
| | | | M6−M0 | 22 | 0.042 | -0.386 to 0.456 | 0.851 | 0.956 | |

| | | Outcome | | | | | | |
|---|---|---|---|---|---|---|---|---|
| **Predictor (M0)** | **layer** | **eye** | **timepoint** | **n** | **ρ** | **95% CI** | **p (uncorr.)** | **q (BH)** |
| VS – FE | pRNFL | AE | M6 | 24 | 0.427 | 0.009 to 0.718 | 0.038 | 0.181 |
| | | | M6−M0 | 24 | 0.344 | -0.082 to 0.663 | 0.100 | 0.327 |
| | | FE | M6 | 24 | 0.151 | -0.271 to 0.525 | 0.480 | 0.685 |
| | | | M6−M0 | 24 | 0.303 | -0.123 to 0.636 | 0.149 | 0.364 |
| | GCL | AE | M6 | 23 | 0.276 | -0.162 to 0.623 | 0.203 | 0.425 |
| | | | M6−M0 | 22 | 0.210 | -0.237 to 0.583 | 0.349 | 0.546 |
| | | FE | M6 | 23 | 0.247 | -0.190 to 0.603 | 0.255 | 0.483 |
| | | | M6−M0 | 22 | 0.212 | -0.235 to 0.585 | 0.344 | 0.546 |
| | IPL | AE | M6 | 23 | 0.234 | -0.203 to 0.593 | 0.282 | 0.514 |
| | | | M6−M0 | 22 | 0.234 | -0.214 to 0.601 | 0.294 | 0.517 |
| | | FE | M6 | 23 | 0.083 | -0.341 to 0.480 | 0.706 | 0.861 |
| | | | M6−M0 | 22 | -0.015 | -0.434 to 0.409 | 0.946 | 0.959 |
| AS – AE | pRNFL | AE | M6 | 24 | -0.157 | -0.529 to 0.266 | 0.465 | 0.684 |
| | | | M6−M0 | 24 | -0.427 | -0.718 to -0.009 | 0.038 | 0.181 |
| | | FE | M6 | 24 | 0.034 | -0.375 to 0.432 | 0.875 | 0.956 |
| | | | M6−M0 | 24 | -0.034 | -0.431 to 0.375 | 0.876 | 0.956 |
| | GCL | AE | M6 | 23 | -0.287 | -0.631 to 0.151 | 0.184 | 0.423 |
| | | | M6−M0 | 22 | -0.319 | -0.659 to 0.129 | 0.148 | 0.364 |
| | | FE | M6 | 23 | -0.048 | -0.451 to 0.372 | 0.829 | 0.956 |
| | | | M6−M0 | 22 | 0.017 | -0.408 to 0.435 | 0.941 | 0.959 |
| | IPL | AE | M6 | 23 | -0.324 | -0.656 to 0.113 | 0.131 | 0.350 |
| | | | M6−M0 | 22 | -0.410 | -0.718 to 0.033 | 0.058 | 0.221 |
| | | FE | M6 | 23 | -0.015 | -0.425 to 0.400 | 0.946 | 0.959 |
| | | | M6−M0 | 22 | -0.120 | -0.516 to 0.319 | 0.596 | 0.766 |
| AS – FE | pRNFL | AE | M6 | 24 | 0.335 | -0.090 to 0.657 | 0.109 | 0.334 |
| | | | M6−M0 | 24 | 0.141 | -0.280 to 0.517 | 0.510 | 0.693 |
| | | FE | M6 | 24 | 0.333 | -0.092 to 0.656 | 0.111 | 0.334 |
| | | | M6−M0 | 24 | -0.052 | -0.446 to 0.359 | 0.810 | 0.956 |
| | GCL | AE | M6 | 23 | 0.190 | -0.245 to 0.561 | 0.386 | 0.591 |
| | | | M6−M0 | 22 | 0.037 | -0.391 to 0.452 | 0.869 | 0.956 |
| | | FE | M6 | 23 | 0.281 | -0.157 to 0.627 | 0.194 | 0.423 |
| | | | M6−M0 | 22 | 0.126 | -0.314 to 0.521 | 0.578 | 0.766 |
| | IPL | AE | M6 | 23 | 0.233 | -0.204 to 0.592 | 0.286 | 0.514 |
| | | | M6−M0 | 22 | -0.120 | -0.517 to 0.319 | 0.594 | 0.766 |
| | | FE | M6 | 23 | 0.205 | -0.231 to 0.572 | 0.348 | 0.546 |
| | | | M6−M0 | 22 | -0.025 | -0.442 to 0.401 | 0.912 | 0.959 |

† $q < 0.05$ after Benjamini–Hochberg correction within the 72-test primary family.

**Abbreviations:** AE – affected eye; AS - arteriolar saturation; AVD – arteriovenous (oxygen) difference; FE – fellow eye; GCL – ganglion cell layer; IPL – inner plexiform layer; M0 – baseline visit; M6 – 6-month follow-up; pRNFL – peripapillary retinal nerve fiber layer; VS – venular saturation.

**Supplementary Table S4.** Sensitivity analyses for Spearman rank correlations between baseline (M0) affected-eye arteriovenous difference (AVD) and six-month affected-eye OCT outcomes surviving primary analysis (Supplementary Table S3). The 95% confidence intervals are analytic Fisher-z intervals with the Bonett–Wright standard error for rank correlations, computed from each test’s own $\rho$ and n. Benjamini–Hochberg false discovery rate-corrected (FDR) q values are corrected within separate 72-test families. Rows marked † survive at $q < 0.05$.

| | **Outcome** | | | | | | | |
|---|---|---|---|---|---|---|---|---|
| **Family** | **layer** | **timepoint** | **n** | **ρ** | **95% CI** | **p (uncorr.)** | **q (BH)** | |
| Partial, controlling days since onset | pRNFL | M6 | 24 | -0.674 | -0.863 to -0.321 | 0.000 | **0.008** | † |
| | | M6−M0 | 24 | -0.733 | -0.892 to -0.415 | 0.000 | **0.003** | † |
| | GCL | M6 | 23 | -0.701 | -0.879 to -0.352 | 0.000 | **0.007** | † |
| | IPL | M6 | 23 | -0.736 | -0.896 to -0.410 | 0.000 | **0.003** | † |
| Partial, controlling AE PI | pRNFL | M6 | 23 | -0.688 | -0.873 to -0.331 | 0.000 | **0.007** | † |
| | | M6−M0 | 23 | -0.738 | -0.896 to -0.413 | 0.000 | **0.002** | † |
| | GCL | M6 | 23 | -0.782 | -0.916 to -0.491 | 0.000 | **0.001** | † |
| | IPL | M6 | 23 | -0.792 | -0.920 to -0.509 | 0.000 | **0.001** | † |
| Partial, controlling AE RI | pRNFL | M6 | 23 | -0.671 | -0.864 to -0.305 | 0.001 | **0.011** | † |
| | | M6−M0 | 23 | -0.727 | -0.891 to -0.394 | 0.000 | **0.003** | † |
| | GCL | M6 | 23 | -0.765 | -0.908 to -0.459 | 0.000 | **0.001** | † |
| | IPL | M6 | 23 | -0.769 | -0.910 to -0.467 | 0.000 | **0.001** | † |
| Partial, controlling EDSS | pRNFL | M6 | 24 | -0.656 | -0.853 to -0.294 | 0.001 | **0.012** | † |
| | | M6−M0 | 24 | -0.721 | -0.886 to -0.395 | 0.000 | **0.005** | † |
| | GCL | M6 | 23 | -0.673 | -0.865 to -0.307 | 0.001 | **0.012** | † |
| | IPL | M6 | 23 | -0.721 | -0.889 to -0.385 | 0.000 | **0.005** | † |
| Subgroup meeting MS criteria at m6 | pRNFL | M6 | 15 | -0.707 | -0.908 to -0.244 | 0.003 | **0.017** | † |
| | | M6−M0 | 15 | -0.800 | -0.941 to -0.421 | 0.000 | **0.011** | † |
| | GCL | M6 | 14 | -0.736 | -0.923 to -0.269 | 0.003 | **0.017** | † |
| | IPL | M6 | 14 | -0.750 | -0.928 to -0.295 | 0.002 | **0.017** | † |
| Subgroup without ION | pRNFL | M6 | 17 | -0.519 | -0.812 to -0.017 | 0.033 | 0.262 | |
| | | M6−M0 | 17 | -0.479 | -0.791 to 0.032 | 0.052 | 0.315 | |
| | GCL | M6 | 16 | -0.618 | -0.866 to -0.128 | 0.011 | 0.193 | |
| | IPL | M6 | 16 | -0.591 | -0.853 to -0.090 | 0.016 | 0.229 | |

† $q < 0.05$ after Benjamini–Hochberg correction within the 72-test primary family.

**Abbreviations:** AVD – arteriovenous (oxygen) difference; GCL – ganglion cell layer; IPL – inner plexiform layer; M0 – baseline visit; M6 – 6-month follow-up; pRNFL – peripapillary retinal nerve fiber layer.

**Supplementary Table S5.** Baseline retinal oximetry by 6-month visual recovery status (hypothesis family H2; 6 tests, n = 24: 6 patients with incomplete recovery versus 18 with complete recovery). Independent-samples Mann–Whitney U tests on the baseline (M0) oximetry values. Z is the standardized test statistic; q values are Benjamini–Hochberg false-discovery-rate (FDR)-corrected within this 6-test family.

| Baseline oximetry measure | Eye | n | Z | p (uncorr.) | q (FDR) | |
|---|---|---|---|---|---|---|
| Arteriolar saturation | AE | 24 | −0.739 | 0.494 | 0.593 | |
| | FE | 24 | −2.631 | 0.007 | **0.044** | **†** |
| Venular saturation | AE | 24 | −1.946 | 0.056 | 0.168 | |
| | FE | 24 | −1.336 | 0.199 | 0.399 | |
| AVD | AE | 24 | 0.875 | 0.415 | 0.593 | |
| | FE | 24 | −0.134 | 0.923 | 0.923 | |

† $q < 0.05$ after Benjamini–Hochberg correction within the 6-test primary family.

**Abbreviations:** AE – affected eye; AVD – arteriovenous (oxygen) difference; FE – fellow eye.

**Supplementary Table S6.** Concurrent oximetry–OCT correlations in patients (hypothesis family H3): Spearman rank correlations between oximetry and retinal-layer thickness measured at the same visit, at baseline (36 tests, H3a) and at month 6 (36 tests, H3b). Benjamini–Hochberg false-discovery-rate (FDR) correction was applied within each 36-test family separately. No test survives correction in either family (smallest q = 0.293 at baseline, 0.587 at month 6).

| Visit | Oximetry measure | OCT outcome | n | ρ | p (uncorr.) | q (FDR) |
|---|---|---|---|---|---|---|
| Baseline (M0) | AS, AE | pRNFL, AE | 31 | 0.412 | 0.021 | 0.354 |
| | | pRNFL, FE | 31 | 0.129 | 0.488 | 0.810 |
| | | GCL, AE | 29 | 0.100 | 0.604 | 0.810 |
| | | GCL, FE | 29 | -0.026 | 0.893 | 0.946 |
| | | IPL, AE | 29 | 0.100 | 0.607 | 0.810 |
| | | IPL, FE | 29 | -0.003 | 0.988 | 0.988 |
| | AS, FE | pRNFL, AE | 31 | 0.129 | 0.488 | 0.810 |
| | | pRNFL, FE | 31 | 0.261 | 0.156 | 0.762 |
| | | GCL, AE | 29 | 0.093 | 0.630 | 0.810 |
| | | GCL, FE | 29 | 0.176 | 0.361 | 0.810 |
| | | IPL, AE | 29 | 0.199 | 0.302 | 0.793 |
| | | IPL, FE | 29 | 0.114 | 0.556 | 0.810 |
| | VS, AE | pRNFL, AE | 31 | 0.134 | 0.473 | 0.810 |
| | | pRNFL, FE | 31 | 0.228 | 0.218 | 0.783 |
| | | GCL, AE | 29 | 0.131 | 0.497 | 0.810 |
| | | GCL, FE | 29 | 0.302 | 0.112 | 0.762 |
| | | IPL, AE | 29 | 0.205 | 0.285 | 0.793 |
| | | IPL, FE | 29 | 0.360 | 0.055 | 0.493 |
| | VS, FE | pRNFL, AE | 31 | 0.069 | 0.713 | 0.855 |
| | | pRNFL, FE | 31 | 0.111 | 0.551 | 0.810 |
| | | GCL, AE | 29 | -0.082 | 0.673 | 0.835 |
| | | GCL, FE | 29 | 0.044 | 0.822 | 0.925 |
| | | IPL, AE | 29 | -0.098 | 0.613 | 0.810 |
| | | IPL, FE | 29 | -0.012 | 0.949 | 0.976 |
| | AVD, AE | pRNFL, AE | 31 | 0.189 | 0.308 | 0.793 |
| | | pRNFL, FE | 31 | -0.253 | 0.169 | 0.762 |
| | | GCL, AE | 29 | -0.209 | 0.276 | 0.793 |
| | | GCL, FE | 29 | -0.405 | 0.029 | 0.354 |
| | | IPL, AE | 29 | -0.273 | 0.152 | 0.762 |
| | | IPL, FE | 29 | -0.482 | 0.008 | 0.293 |
| | AVD, FE | pRNFL, AE | 31 | 0.092 | 0.622 | 0.810 |
| | | pRNFL, FE | 31 | 0.137 | 0.463 | 0.810 |
| | | GCL, AE | 29 | 0.160 | 0.408 | 0.810 |
| | | GCL, FE | 29 | 0.036 | 0.853 | 0.930 |
| | | IPL, AE | 29 | 0.239 | 0.212 | 0.783 |
| | | IPL, FE | 29 | 0.048 | 0.804 | 0.925 |

| **Visit** | **Oximetry measure** | **OCT outcome** | **n** | **ρ** | **p (uncorr.)** | **q (FDR)** |
|---|---|---|---|---|---|---|
| Month 6 (M6) | AS, AE | pRNFL, AE | 26 | −0.466 | 0.016 | 0.587 |
| | | pRNFL, FE | 26 | −0.209 | 0.305 | 0.966 |
| | | GCL, AE | 25 | −0.330 | 0.107 | 0.966 |
| | | GCL, FE | 25 | −0.287 | 0.164 | 0.966 |
| | | IPL, AE | 25 | −0.357 | 0.080 | 0.966 |
| | | IPL, FE | 25 | −0.281 | 0.173 | 0.966 |
| | AS, FE | pRNFL, AE | 26 | −0.163 | 0.426 | 0.966 |
| | | pRNFL, FE | 26 | −0.067 | 0.743 | 0.966 |
| | | GCL, AE | 25 | −0.009 | 0.965 | 0.966 |
| | | GCL, FE | 25 | −0.210 | 0.313 | 0.966 |
| | | IPL, AE | 25 | −0.071 | 0.736 | 0.966 |
| | | IPL, FE | 25 | −0.271 | 0.191 | 0.966 |
| | VS, AE | pRNFL, AE | 26 | −0.118 | 0.566 | 0.966 |
| | | pRNFL, FE | 26 | −0.113 | 0.583 | 0.966 |
| | | GCL, AE | 25 | −0.070 | 0.740 | 0.966 |
| | | GCL, FE | 25 | −0.121 | 0.563 | 0.966 |
| | | IPL, AE | 25 | −0.122 | 0.560 | 0.966 |
| | | IPL, FE | 25 | −0.092 | 0.663 | 0.966 |
| | VS, FE | pRNFL, AE | 26 | 0.058 | 0.777 | 0.966 |
| | | pRNFL, FE | 26 | −0.029 | 0.889 | 0.966 |
| | | GCL, AE | 25 | 0.078 | 0.710 | 0.966 |
| | | GCL, FE | 25 | −0.012 | 0.955 | 0.966 |
| | | IPL, AE | 25 | −0.013 | 0.950 | 0.966 |
| | | IPL, FE | 25 | −0.202 | 0.332 | 0.966 |
| | AVD, AE | pRNFL, AE | 26 | −0.128 | 0.533 | 0.966 |
| | | pRNFL, FE | 26 | 0.089 | 0.667 | 0.966 |
| | | GCL, AE | 25 | −0.110 | 0.600 | 0.966 |
| | | GCL, FE | 25 | −0.025 | 0.907 | 0.966 |
| | | IPL, AE | 25 | −0.060 | 0.777 | 0.966 |
| | | IPL, FE | 25 | −0.043 | 0.837 | 0.966 |
| | AVD, FE | pRNFL, AE | 26 | −0.072 | 0.728 | 0.966 |
| | | pRNFL, FE | 26 | 0.074 | 0.720 | 0.966 |
| | | GCL, AE | 25 | −0.009 | 0.966 | 0.966 |
| | | GCL, FE | 25 | 0.044 | 0.836 | 0.966 |
| | | IPL, AE | 25 | 0.024 | 0.911 | 0.966 |
| | | IPL, FE | 25 | 0.195 | 0.351 | 0.966 |

**Abbreviations:** AE – affected eye; AS - arteriolar saturation; AVD – arteriovenous (oxygen) difference; FE – fellow eye; GCL – ganglion cell layer; IPL – inner plexiform layer; M0 – baseline visit; M6 – 6-month follow-up; pRNFL – peripapillary retinal nerve fiber layer; VS – venular saturation.

**Supplementary Table S7.** Concurrent oximetry–OCT correlations in **healthy controls** (hypothesis family H4; 36 tests, n = 59 controls with oximetry). Eyes were assigned as “affected” and “fellow” by randomization in the control group. No test survives Benjamini–Hochberg false-discovery-rate (FDR) correction within the family (smallest q = 0.451).

| Oximetry measure | OCT outcome | n | ρ | p (uncorr.) | q (FDR) |
|---|---|---|---|---|---|
| AS, AE | pRNFL, AE | 59 | −0.026 | 0.845 | 0.921 |
| | pRNFL, FE | 59 | 0.050 | 0.706 | 0.847 |
| | GCL, AE | 59 | −0.187 | 0.157 | 0.451 |
| | GCL, FE | 59 | −0.210 | 0.110 | 0.451 |
| | IPL, AE | 59 | −0.173 | 0.191 | 0.451 |
| | IPL, FE | 59 | −0.100 | 0.451 | 0.737 |
| AS, FE | pRNFL, AE | 59 | 0.018 | 0.895 | 0.921 |
| | pRNFL, FE | 59 | 0.063 | 0.636 | 0.829 |
| | GCL, AE | 59 | −0.206 | 0.118 | 0.451 |
| | GCL, FE | 59 | −0.214 | 0.104 | 0.451 |
| | IPL, AE | 59 | −0.234 | 0.074 | 0.451 |
| | IPL, FE | 59 | −0.197 | 0.135 | 0.451 |
| VS, AE | pRNFL, AE | 59 | −0.071 | 0.595 | 0.824 |
| | pRNFL, FE | 59 | −0.005 | 0.971 | 0.971 |
| | GCL, AE | 59 | −0.267 | 0.041 | 0.451 |
| | GCL, FE | 59 | −0.286 | 0.028 | 0.451 |
| | IPL, AE | 59 | −0.253 | 0.054 | 0.451 |
| | IPL, FE | 59 | −0.219 | 0.096 | 0.451 |
| VS, FE | pRNFL, AE | 59 | −0.019 | 0.884 | 0.921 |
| | pRNFL, FE | 59 | −0.071 | 0.593 | 0.824 |
| | GCL, AE | 59 | −0.172 | 0.192 | 0.451 |
| | GCL, FE | 59 | −0.184 | 0.162 | 0.451 |
| | IPL, AE | 59 | −0.057 | 0.668 | 0.829 |
| | IPL, FE | 59 | −0.148 | 0.263 | 0.498 |
| AVD, AE | pRNFL, AE | 59 | 0.073 | 0.583 | 0.824 |
| | pRNFL, FE | 59 | 0.102 | 0.442 | 0.737 |
| | GCL, AE | 59 | 0.169 | 0.201 | 0.451 |
| | GCL, FE | 59 | 0.188 | 0.154 | 0.451 |
| | IPL, AE | 59 | 0.149 | 0.258 | 0.498 |
| | IPL, FE | 59 | 0.183 | 0.166 | 0.451 |
| AVD, FE | pRNFL, AE | 59 | 0.044 | 0.739 | 0.858 |
| | pRNFL, FE | 59 | 0.154 | 0.244 | 0.498 |
| | GCL, AE | 59 | 0.061 | 0.645 | 0.829 |
| | GCL, FE | 59 | 0.110 | 0.407 | 0.733 |
| | IPL, AE | 59 | −0.039 | 0.768 | 0.864 |
| | IPL, FE | 59 | 0.071 | 0.593 | 0.824 |

**Abbreviations:** AS - arteriolar saturation; AVD – arteriovenous (oxygen) difference; FE – fellow eye; GCL – ganglion cell layer; IPL – inner plexiform layer; pRNFL – peripapillary retinal nerve fiber layer; VS – venular saturation.

**Supplementary Table S8.** Patients versus healthy controls (hypothesis family H7): independent-samples Mann–Whitney U tests. Benjamini–Hochberg false-discovery-rate (FDR) correction was applied within a 36-test family (patients $n_1 = 34$ for baseline and $n_1 = 26$ for follow-up tests, respectively; controls $n_2 = 60$).

| Timepoint | Variable | Eye | $n_1$ | $n_2$ | p (uncorr.) | q (FDR) | |
|---|---|---|---|---|---|---|---|
| M0 | AS | AE | 31 | 59 | 0.133 | 0.248 | |
| | | FE | 31 | 59 | 0.828 | 0.931 | |
| | VS | AE | 31 | 59 | 0.143 | 0.248 | |
| | | FE | 31 | 59 | 0.177 | 0.290 | |
| | AVD | AE | 31 | 59 | 0.472 | 0.630 | |
| | | FE | 31 | 59 | 0.113 | 0.240 | |
| | pRNFL | AE | 34 | 60 | 0.234 | 0.367 | |
| | | FE | 34 | 60 | 0.348 | 0.523 | |
| | GCL | AE | 32 | 60 | <0.001 | **0.002** | † |
| | | FE | 32 | 60 | 0.013 | **0.032** | † |
| | IPL | AE | 32 | 60 | 0.004 | **0.016** | † |
| | | FE | 32 | 60 | 0.009 | **0.025** | † |
| M3 | AS | AE | 24 | 59 | 0.473 | 0.630 | |
| | | FE | 24 | 59 | 0.600 | 0.720 | |
| | VS | AE | 24 | 59 | 0.896 | 0.949 | |
| | | FE | 24 | 59 | 0.728 | 0.846 | |
| | AVD | AE | 24 | 59 | 0.936 | 0.963 | |
| | | FE | 24 | 59 | 0.569 | 0.720 | |
| | pRNFL | AE | 26 | 60 | 0.004 | **0.016** | † |
| | | FE | 26 | 60 | 0.145 | 0.248 | |
| | GCL | AE | 25 | 60 | <0.001 | **<0.001** | † |
| | | FE | 25 | 60 | 0.004 | **0.016** | † |
| | IPL | AE | 25 | 60 | <0.001 | **<0.001** | † |
| | | FE | 25 | 60 | 0.005 | **0.018** | † |
| M6 | AS | AE | 26 | 59 | 0.385 | 0.555 | |
| | | FE | 26 | 59 | 0.591 | 0.720 | |
| | VS | AE | 26 | 59 | 0.882 | 0.949 | |
| | | FE | 26 | 59 | 0.056 | 0.134 | |
| | AVD | AE | 26 | 59 | 0.981 | 0.981 | |
| | | FE | 26 | 59 | 0.065 | 0.146 | |
| | pRNFL | AE | 26 | 60 | <0.001 | **0.001** | † |
| | | FE | 26 | 60 | 0.131 | 0.248 | |
| | GCL | AE | 25 | 60 | <0.001 | **<0.001** | † |
| | | FE | 25 | 60 | 0.005 | **0.018** | † |
| | IPL | AE | 25 | 60 | <0.001 | **<0.001** | † |
| | | FE | 25 | 60 | 0.008 | **0.023** | † |

† $q < 0.05$ after Benjamini–Hochberg correction within the 36-test primary family.

**Abbreviations:** AS - arteriolar saturation; AVD – arteriovenous (oxygen) difference; FE – fellow eye; GCL – ganglion cell layer; IPL – inner plexiform layer; M0 – baseline visit; M3 – 3-month follow-up; M6 – 6-month follow-up; pRNFL – peripapillary retinal nerve fiber layer; VS – venular saturation.

**Supplementary Table S9.** Within-patient change across the follow-up (hypothesis family H8): Wilcoxon signed-rank tests on every consecutive and end-to-end interval. Benjamini–Hochberg correction was applied within a 36-test family.

| Variable | Eye | Interval | n | Z | p (uncorr.) | q (BH) | |
|---|---|---|---|---|---|---|---|
| AS | AE | M0 → M3 | 22 | −0.387 | 0.699 | 0.898 | |
| | | M0 → M6 | 24 | 0.401 | 0.689 | 0.898 | |
| | | M3 → M6 | 24 | 0.263 | 0.792 | 0.922 | |
| | FE | M0 → M3 | 22 | −0.040 | 0.968 | 0.974 | |
| | | M0 → M6 | 24 | 0.853 | 0.393 | 0.708 | |
| | | M3 → M6 | 24 | 0.970 | 0.332 | 0.630 | |
| VS | AE | M0 → M3 | 22 | −0.798 | 0.425 | 0.711 | |
| | | M0 → M6 | 24 | −0.458 | 0.647 | 0.898 | |
| | | M3 → M6 | 24 | −0.290 | 0.772 | 0.922 | |
| | FE | M0 → M3 | 22 | −1.413 | 0.158 | 0.437 | |
| | | M0 → M6 | 24 | 0.436 | 0.663 | 0.898 | |
| | | M3 → M6 | 24 | 1.177 | 0.239 | 0.556 | |
| AVD | AE | M0 → M3 | 22 | 0.032 | 0.974 | 0.974 | |
| | | M0 → M6 | 24 | 0.183 | 0.855 | 0.933 | |
| | | M3 → M6 | 24 | −0.229 | 0.819 | 0.922 | |
| | FE | M0 → M3 | 22 | 1.537 | 0.124 | 0.373 | |
| | | M0 → M6 | 24 | −0.262 | 0.794 | 0.922 | |
| | | M3 → M6 | 24 | −1.158 | 0.247 | 0.556 | |
| pRNFL | AE | M0 → M3 | 26 | **−3.271** | 0.001 | **0.016** | **†** |
| | | M0 → M6 | 26 | **−3.595** | 0.000 | **0.012** | **†** |
| | | M3 → M6 | 26 | **−2.964** | 0.003 | **0.018** | **†** |
| | FE | M0 → M3 | 26 | 1.635 | 0.102 | 0.334 | |
| | | M0 → M6 | 26 | 1.011 | 0.312 | 0.624 | |
| | | M3 → M6 | 26 | 0.142 | 0.887 | 0.939 | |
| GCL | AE | M0 → M3 | 24 | **−3.058** | 0.002 | **0.016** | **†** |
| | | M0 → M6 | 24 | **−3.115** | 0.002 | **0.016** | **†** |
| | | M3 → M6 | 25 | −1.029 | 0.303 | 0.624 | |
| | FE | M0 → M3 | 24 | **2.867** | 0.004 | **0.021** | **†** |
| | | M0 → M6 | 24 | 2.081 | 0.037 | 0.150 | |
| | | M3 → M6 | 25 | −0.781 | 0.435 | 0.711 | |
| IPL | AE | M0 → M3 | 24 | **−2.829** | 0.005 | **0.021** | **†** |
| | | M0 → M6 | 24 | **−3.144** | 0.002 | **0.016** | **†** |
| | | M3 → M6 | 25 | −1.967 | 0.049 | 0.177 | |
| | FE | M0 → M3 | 24 | 0.749 | 0.454 | 0.711 | |
| | | M0 → M6 | 24 | 1.309 | 0.190 | 0.490 | |
| | | M3 → M6 | 25 | 0.533 | 0.594 | 0.891 | |

† $q < 0.05$ after Benjamini–Hochberg correction within the 36-test primary family.

**Abbreviations:** AS - arteriolar saturation; AVD – arteriovenous (oxygen) difference; FE – fellow eye; GCL – ganglion cell layer; IPL – inner plexiform layer; M0 – baseline visit; M3 – 3-month follow-up; M6 – 6-month follow-up; pRNFL – peripapillary retinal nerve fiber layer; VS – venular saturation.
